# Plasma proteomic signatures and prediction of incident psoriatic arthritis

**DOI:** 10.64898/2026.12.13.26370200

**Authors:** Wenjie Cheng, Jacob Corum Williams, Zhirong Yao, Sizheng Steven Zhao

## Abstract

**Background:** Identifying individuals with psoriasis at increased risk of psoriatic arthritis (PsA) is clinically important but remains challenging, given the limited discriminatory ability of existing clinical and genetic predictors. Circulating proteins may reflect biological processes preceding PsA diagnosis and provide complementary information for PsA risk prediction.

**Objectives:** To identify plasma proteins associated with incident PsA in the general population and among individuals with cutaneous-only psoriasis (PsC); compare these signatures with incident psoriasis and established psoriatic disease; and evaluate the predictive performance of proteomic risk scores alongside clinical and genetic predictors.

**Methods:** We analysed 43,470 UK Biobank participants with baseline Olink Explore measurements of 2,537 plasma proteins. Incident PsA was studied among participants without PsA at baseline (85 events), and progression to PsA among 867 participants with prevalent PsC (42 events). Protein-wise associations were estimated using multivariable Cox models with false discovery rate control. We also examined protein associations with incident psoriasis and cross-sectional proteomic signatures of prevalent PsC and PsA. Protein risk scores (ProRS) were developed and evaluated using elastic-net Cox regression with nested cross-validation.

**Results:** Fifteen proteins were significantly associated with incident PsA, including IL19, PI3, IL6, MMP7, TCL1A and PGF. Among participants with prevalent PsC, six proteins were associated with incident PsA, including CCL20, IL19, PI3 and SOD3. Comparison with incident psoriasis and prevalent PsC/PsA showed partial overlap with broader psoriatic inflammatory signatures, alongside signals related to systemic inflammation, vascular and tissue remodelling, and oxidative stress. In the general population, the ProRS showed better discrimination than the psoriasis polygenic risk score (C-index 0.75 vs 0.66; ΔC-index 0.09, 95% CI 0.02-0.17) and improved discrimination when added to clinical predictors (C-index 0.86 vs 0.82; ΔC-index 0.05, 0.01-0.08). Among participants with prevalent PsC, C-indices were 0.65, 0.60 and 0.67 for the ProRS, clinical and combined models, respectively.

**Conclusions:** Plasma proteomic profiling identified proteins associated with subsequent PsA diagnosis, including progression from established psoriasis. The ProRS improved risk discrimination beyond clinical predictors in the general population, although discrimination among individuals with psoriasis remained modest. These findings identify candidate biomarkers for further evaluation in clinically characterised psoriasis cohorts.

## Introduction

Psoriatic arthritis (PsA) is a heterogeneous inflammatory disease that can lead to irreversible joint damage, impaired function, and reduced quality of life^1,2^. Up to 30% of individuals with cutaneous-only psoriasis (PsC) develop PsA^3^. Although PsC typically precedes arthritis, accurate prediction of progression to PsA remains challenging in routine practice^4^. Diagnostic delay is common and is associated with worse outcomes^5^, highlighting the need for approaches that identify individuals at increased risk before persistent inflammatory arthritis is established.

Current PsA risk assessment depends mainly on clinical features (e.g., nail disease, obesity, smoking) alongside genetic markers including HLA alleles^6,7^. These factors broadly stratify risk but have limited ability to define the timing or biological state of transition from PsC to PsA. More precise risk stratification could support targeted musculoskeletal surveillance, facilitate early interception and preventive clinical trials, and guide personalised therapeutic strategies and modifiable risk management in people with PsC.

Circulating proteins provide a dynamic measure of inflammatory and tissue-remodelling processes that may precede PsA diagnosis. Unlike static germline genetic markers, plasma proteomic profiles capture evolving disease activity and therefore offer a complementary approach to risk prediction^8^. We conducted a large-scale prospective plasma proteomic study to identify circulating proteins associated with subsequent PsA diagnosis, both in the general population and among individuals with cutaneous-only psoriasis, and to assess whether proteomic profiles improve risk discrimination beyond clinical and genetic predictors. To contextualise these findings within the broader biology of psoriatic disease, we compared proteomic signatures of incident PsA with those of incident psoriasis and prevalent PsC and PsA.

## Methods

### Study design and population

We conducted a series of prospective and cross-sectional plasma proteomic analyses using data from the UK Biobank Pharma Proteomics Project (UKB-PPP)^9^. The primary prospective analyses examined incident PsA in two settings: the overall population free of PsA at baseline, and the clinically relevant subgroup with prevalent PsC at risk of progression to PsA. Additional analyses examined incident psoriasis to distinguish general psoriasis-related biology from PsA risk signals, and cross-sectional prevalent PsC and PsA analyses to contextualise prospective findings against established disease signatures. Finally, prediction analyses evaluated the predictive performance of proteomic risk scores alongside clinical and genetic predictors.

UK Biobank is a prospective population-based cohort of approximately 500,000 participants aged 40-69 years at recruitment between 2006 and 2010^10^. The large-scale plasma proteomic profiling was performed on 54,306 participants using the Olink Explore 3072 platform^9^. Analyses were restricted to unrelated participants with available proteomic measurements, concordant self-reported and genetically inferred sex, and <20% protein missingness. Related individuals were excluded (kinship coefficient ≥ 0.0884). After quality control, the final analytic proteomic cohort included 43,470 participants.

### Proteomic profiling

Plasma proteins were quantified by Olink proximity extension assay, with data processing and quality control performed in line with previously established UKB-PPP pipelines^9^. Protein abundance was reported as normalized protein expression (NPX) values on a log₂ scale. Proteins were excluded if NPX values were missing in ≥20% of participants, if ≥50% of measurements failed protein-level quality-control criteria, or if ≥80% of values were below the assay-specific limit of detection. After filtering, 2,537 proteins were retained for analysis.

### Definition of psoriatic disease outcomes and analysis sets

PsA and psoriasis were identified using linked hospital inpatient data or primary care records (codes provided in Table S1). Repeated coding or agreement between data sources was not required. The earliest recorded diagnostic code was used to assign the date of diagnosis. PsC was defined as cutaneous-only psoriasis without a recorded diagnosis of PsA at baseline, whereas PsA was defined by diagnostic codes for psoriatic arthritis regardless of accompanying skin manifestations. Participants with seropositive rheumatoid arthritis were excluded from the prospective PsA analyses to reduce potential diagnostic misclassification. “Psoriasis” refers to cutaneous disease with or without concomitant PsA. Prevalent disease was defined as a diagnosis code recorded before or at baseline UKB assessment. Incident disease was defined as a first recorded diagnosis after baseline during follow-up, which may not correspond to the true onset of disease. Follow-up time was calculated from baseline assessment to the earliest of disease diagnosis, death, or the final available date of linked health-record data (1 April 2022). Death before the outcome was treated as a censoring event in the cause-specific Cox analyses. Analysis sets were defined according to baseline disease status and outcome of interest: incident PsA, PsC-to-PsA progression, incident psoriasis, and cross-sectional prevalent PsC/PsA comparisons.

### Clinical and genetic predictors

Clinical covariates included age, sex, self-reported ethnicity (white or non-white), smoking status (current, former, never), body mass index (BMI, kg/m²), Townsend deprivation index (socioeconomic deprivation metric), and C-reactive protein (CRP, mg/L). Genetic predictors included HLA-C*06:02, HLA-B*27:05, and a psoriasis polygenic risk score (PRS). HLA alleles were imputed from SNP genotype data using HLA*IMP:02^11^. The psoriasis PRS was obtained from the UK Biobank PRS Release Standard Set, trained using four external GWAS datasets^12^ and subsequently evaluated in a formal benchmarking study^13^. Genetic predictors were analysed as comparators for proteomic prediction within the UKB-PPP cohort.

### Prospective proteomic association analyses

A Cox proportional hazards framework was used for all prospective protein-wise analyses. Separate models were fitted for each of the 2,537 proteins and each prospective outcome. Hazard ratios and 95% confidence intervals were estimated per one-unit higher NPX protein abundance. Multiple testing was controlled using false discovery rate (FDR).

The population-level incident PsA analysis examined participants without PsA at baseline. Models were adjusted for age, sex, ethnicity, BMI, smoking status, Townsend deprivation index, and CRP. CRP was included as a proxy for systemic inflammatory activity that may influence both circulating protein levels and PsA risk. PsC status was incorporated as a time-varying covariate in the general-population PsA analysis to account for the dynamic occurrence of psoriasis during follow-up and its clinical relationship with subsequent PsA.

The PsC-to-PsA progression analysis used the same Cox model among participants with prevalent PsC at baseline. Owing to limited event numbers, PsC subgroup analyses were interpreted cautiously. Models additionally adjusted for baseline methotrexate use and time from the first recorded psoriasis code to baseline, as proxies for disease severity and duration. The incident psoriasis analysis was restricted to participants without psoriasis at baseline and used the same modelling approach as the incident PsA analysis. No imputation was performed in the prospective protein-wise association analyses. Each protein was modelled separately using participants with non-missing measurements for that protein and complete covariates.

### Contextual cross-sectional analyses of prevalent psoriatic disease

Cross-sectional analyses were performed to characterise proteomic signatures of established PsC and PsA. Multivariable linear regression was used to compare plasma protein abundance between PsC and controls, and between PsA and controls. Models were adjusted for age, sex, ethnicity, BMI and Townsend deprivation index. Differential protein abundance was defined by an FDR-adjusted P < 0.05 and an absolute beta coefficient |β| > 0.2. These comparisons were undertaken to contextualise proteins associated with incident PsA as potential early risk signals, established disease markers, or general psoriatic inflammation.

### Functional pathway enrichment analysis of significant plasma proteins

Pathway enrichment analyses were performed to identify biological pathways represented among significant proteins from prospective and cross-sectional analyses. Protein sets were analysed separately according to study-defined functional categories. For cross-sectional analyses, proteins significant at FDR-adjusted P < 0.05 were included in enrichment analyses irrespective of effect size. Gene Ontology and Kyoto Encyclopedia of Genes and Genomes (KEGG) enrichment analyses were performed using the clusterProfiler R package, with all 2,537 quantified proteins as the background. Pathways containing fewer than 10 or more than 500 genes were excluded. Multiple testing was corrected using the Benjamini-Hochberg false discovery rate procedure, with FDR-adjusted P < 0.05 considered statistically significant. Pathways enriched in prospective analyses were considered potentially related to incident PsA risk, whereas those enriched in prevalent disease analyses were considered reflective of established disease biology, treatment effects, and/or chronic inflammatory burden.

### Proteomic, clinical, and genetic prediction models

Prediction analyses were conducted separately from protein-wise association analyses. Proteins were modelled jointly to predict incident PsA using nested cross-validated penalised Cox models with an elastic net penalty (α = 0.5). Protein risk scores (ProRS) were constructed as weighted linear combinations of selected proteins based on model-derived coefficients.

Clinical, genetic, proteomic, and combined models were compared to evaluate incremental predictive performance. Clinical models included the clinical covariates described above and baseline methotrexate use, together with baseline PsC status in the population-level analysis. Genetic models included the psoriasis PRS. HLA variants were not retained because of limited predictive contribution in univariable analyses. Combined models incorporated proteomic risk scores with clinical predictors. Prediction analyses were restricted to participants with available psoriasis PRS data.

A 3-by-3 nested cross-validation framework was used, in which outer folds were stratified by event status and used for model evaluation, and inner folds were used to optimise the regularisation parameter. The number of events, C-index and selected proteins for each outer fold are reported (Tables S12-S13). Protein imputation (k-nearest-neighbour, k = 10), standardization, protein selection through the elastic-net penalty and tuning of the regularisation parameter were all performed within the respective inner and outer training folds, with the resulting procedures applied to the corresponding held-out fold; held-out outcomes were not used. Clinical covariates (0.89% missing) were imputed within each training fold by regression on age, sex and ethnicity. Discrimination was assessed using Harrell’s C-index and the 10-year time-dependent area under the receiver operating characteristic curve, with pooled C-indices calculated from out-of-fold predicted absolute risks to place predictions from fold-specific models on a common scale. Bootstrap resampling of out-of-fold predictions with 1,000 iterations within outer folds was used to estimate 95% confidence intervals for pooled C-indices and for differences in C-index between models.

Prediction analyses were repeated among participants with prevalent PsC at baseline using the same framework, omitting baseline PsC status from the clinical model. Owing to the limited number of incident PsA events, these analyses were considered exploratory.

Calibration was assessed by the calibration slope (ideal value 1), estimated by entering the complementary log-log-transformed pooled out-of-fold 10-year predicted risks into a Cox model stratified by outer fold. Absolute 5- and 10-year PsA risks were estimated using the Kaplan-Meier method for participants in the highest ProRS quintile versus the remaining four quintiles, with ProRS values derived from out-of-fold predictions.

### Sensitivity analyses

Sensitivity analyses were conducted to test the robustness of primary findings. Prospective analyses were repeated after excluding incident cases diagnosed within the first year of follow-up to reduce potential bias from undiagnosed baseline disease. Prospective protein-wise associations for incident PsA, incident psoriasis, and PsC-to-PsA progression were re-estimated without CRP adjustment. Cross-sectional analyses for PsA were additionally adjusted for methotrexate use, both as a proxy for disease severity and to account for potential treatment-related differences in protein abundance. Potential technical and biological confounding was evaluated using covariates derived from Pietzner et al.^14^ (implemented in the Prodente R package), which provides, for each Olink protein, the participant characteristics that explain variation in its plasma levels in UK Biobank. Enrichment of these characteristics among significant proteins was tested using Fisher’s exact test against a background of the 2,537 proteins measured in this study (Figure S1), and associations were re-estimated after additional adjustment for the characteristics identified for each protein (Table S14).

## Results

### Cohort characteristics and PsA incidence

This study included 43,470 participants with plasma proteomic data from the UKB-PPP (Table 1). Of the 43,318 participants free of PsA at baseline and included in the prospective analyses, 867 had PsC and were additionally evaluated for PsA progression. Over a median follow-up of 10.1 years, 85 incident PsA cases were identified, corresponding to an incidence rate of 0.21 per 1,000 person-years. Of these, 42 occurred among participants with baseline PsC, an incidence rate of 5.41 per 1,000 person-years.

**Table 1.** Baseline characteristics of participants included in prospective psoriatic disease analyses.

| **Characteristic** | **Incident psoriasis cohort** | **Incident PsA cohort** | **Baseline PsC subgroup** |
|---|---|---|---|
| No. of participants | 42,502 | 43,318 | 867 |
| No. of incident cases | 408 | 85 | 42 |
| Follow-up years, median (IQR) | 10.1 (8.3-11.5) | 10.1 (8.3-11.5) | 9.7 (7.3-11.1) |
| Total person-years (k) | 404.5 | 413.5 | 7.8 |
| Incidence rate per 1,000 person-years | 1.01 | 0.21 | 5.41 |
| Age, median (IQR) | 58 (50-64) | 58 (50-64) | 59 (52-64) |
| BMI, median (IQR) | 26.8 (24.2-29.9) | 26.8 (24.2-29.9) | 27.2 (24.6-30.5) |
| Female sex, % | 54.1 | 54.1 | 51.6 |
| White ethnicity, % | 93.4 | 93.4 | 96.7 |
| Never smoking, % | 54.3 | 54.1 | 45.8 |
| Former smoking, % | 34.8 | 34.9 | 41.9 |
| Current smoking, % | 10.6 | 10.6 | 12.3 |

Abbreviations: BMI, body mass index; IQR, interquartile range; PsA, psoriatic arthritis; PsC, cutaneous-only psoriasis.

### Proteomic correlates of incident PsA

Multivariable-adjusted Cox proportional hazards models were used to evaluate associations between 2,537 plasma proteins and incident PsA. Fifteen circulating proteins were significantly associated with incident PsA risk (FDR-adjusted P < 0.05), including key inflammatory mediators IL19 (HR 1.6, 95% CI 1.4-1.9), PI3 (Peptidase inhibitor 3, elafin) (HR 1.9, 1.6-2.3), and IL6 (HR 1.6, 1.3-1.8) (Figure 1a, Table S2). Additional signals included proteins involved in tissue remodelling and inflammation (MMP7, HR 2.2, 1.5-3.4) and B-cell regulation (TCL1A, HR 0.7, 0.6-0.8) (Figure 1a, Table S2). Associations were observed in plasma samples collected before the first recorded PsA diagnosis.

**Figure 1.**
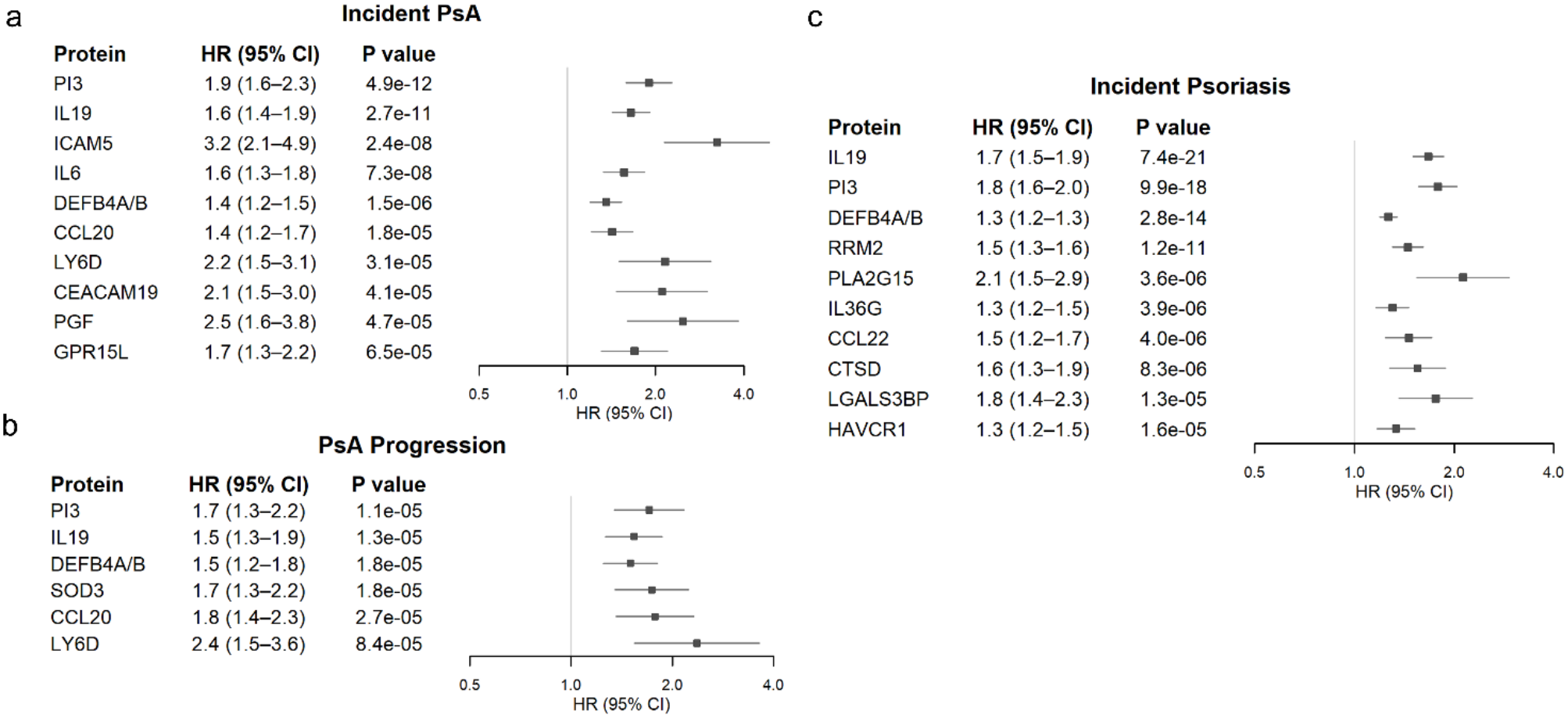
Plasma protein associations with incident psoriatic disease outcomes. Plasma protein associations with incident PsA in the general population (a; 85 events among 43,318 participants), progression from PsC to PsA (b; 42 events among 867 participants) and incident psoriasis (c; 408 events among 42,502 participants). Associations were estimated using multivariable Cox proportional hazards models and are presented as HRs with 95% CIs per one-unit higher NPX. Up to 10 proteins with FDR-adjusted P < 0.05 are shown for each outcome, ranked by unadjusted P values. P values shown in the figure are unadjusted, and FDR-adjusted P values are provided in Tables S2-S4. Abbreviations: PsA, psoriatic arthritis; PsC, cutaneous-only psoriasis; HR, hazard ratio; CI, confidence interval; NPX, normalized protein expression.

### Proteomic signatures of PsA progression in PsC

To characterise biomarkers associated with progression from PsC to PsA, analyses were restricted to participants with baseline PsC. Six proteins were associated with PsA progression, five of which overlapped with risk markers identified in the general population, including CCL20, IL19 and PI3 (Figure 1b, Table S3). SOD3 (HR 1.7, 1.3-2.2), an extracellular superoxide dismutase, was identified only in this subgroup.

### Incident psoriasis as a contextual comparator

Among 42,502 participants free of baseline psoriasis, the incidence of recorded psoriasis diagnoses was 1.01 per 1,000 person-years, with 408 incident psoriasis cases. In total, 48 proteins were linked to incident psoriasis, many related to skin barrier and inflammatory processes, including IL36G (HR 1.3, 1.2-1.5), an epithelial inflammatory cytokine, and SBSN (HR 1.6, 1.2-2.1), a keratinocyte differentiation protein (Figure 1c, Table S4).

IL19, PI3 and DEFB4A/B were shared signals across incident psoriasis, incident PsA and PsC-to-PsA progression (Figure 2a), with elevated levels also observed in prevalent psoriatic disease. Notably, levels of these proteins were already elevated years before the first recorded PsA diagnosis and were higher among individuals with baseline PsC who subsequently developed PsA than among those who did not (Figure 2b). In contrast, SOD3 reached statistical significance only in the PsC-to-PsA progression analysis.

**Figure 2.**
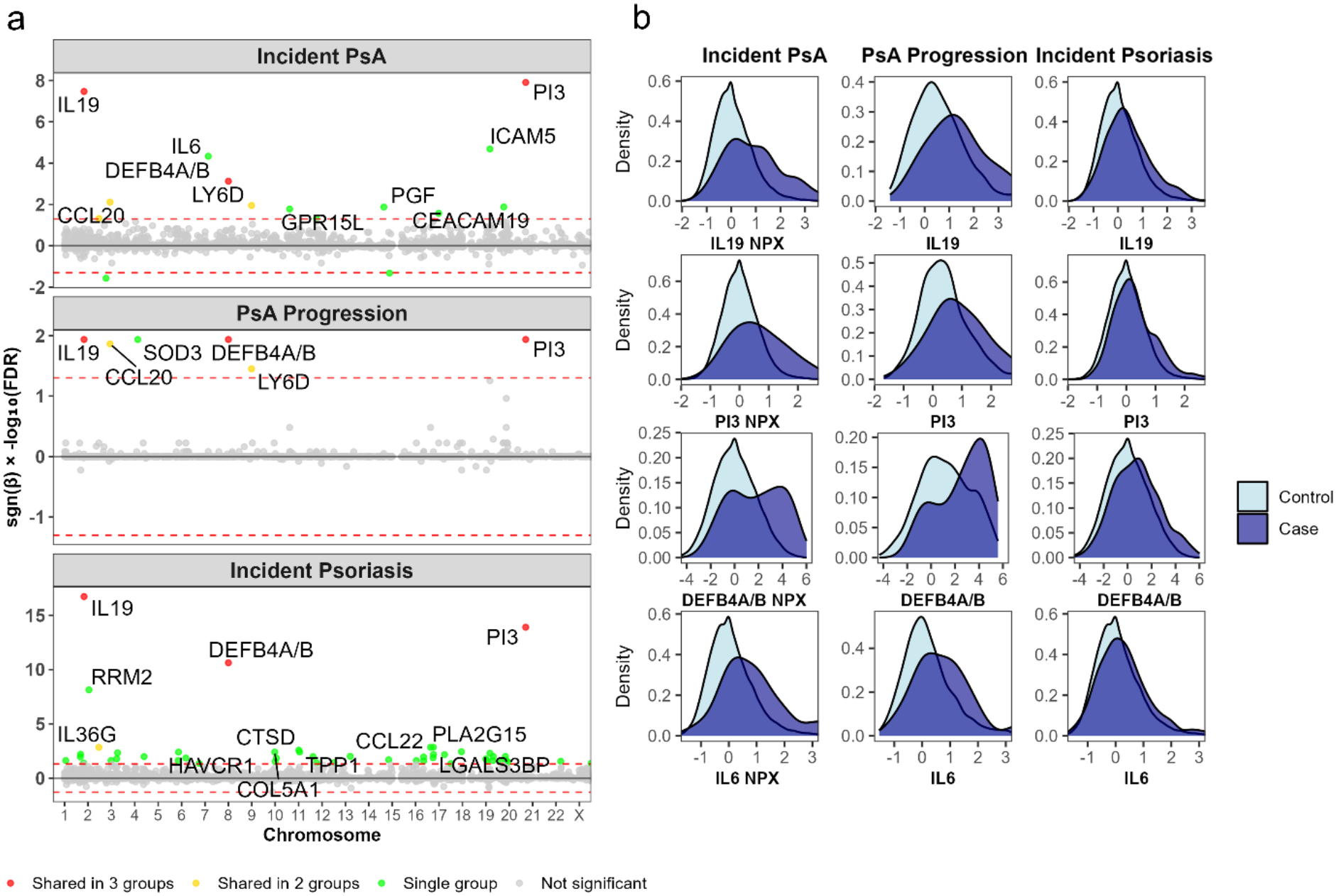
Associations of circulating protein levels with incident PsA, PsC-to-PsA progression, and incident psoriasis. (a) Miami plot showing plasma proteomic associations across the three outcomes. The x-axis represents chromosomal position and the y-axis represents signed −log10(FDR-adjusted *P* values). Red dashed lines indicate the significance threshold (FDR-adjusted *P* < 0.05). Proteins significant in three, two, or one outcome groups are highlighted in red, gold, and green, respectively. (b) Density plots of baseline NPX values for selected proteins (IL19, PI3, DEFB4A/B, and IL6) comparing baseline protein levels by subsequent disease status in the three prospective analyses. Abbreviations: PsA, psoriatic arthritis; NPX, normalized protein expression; FDR, false discovery rate.

### Cross-sectional proteomic signatures

Cross-sectional proteomic profiles were analysed at baseline among 868 patients with prevalent PsC and 115 patients with prevalent PsA. Controls were participants without prevalent psoriasis. A total of 62 proteins showed differential abundance in established PsA (FDR-adjusted P < 0.05 and |β| > 0.2), of which 61 were elevated and one was reduced. These molecules encompassed inflammatory mediators and tissue-damaging factors, including TNF, MMP3, S100A12 and CASP1. Notably, CHI3L1, PADI4 and GDF15 participate in cartilage homeostasis, synovial activation and bone remodelling, consistent with systemic inflammation and joint pathological alterations observed in PsA (Figure 3a, Table S5).

**Figure 3.**
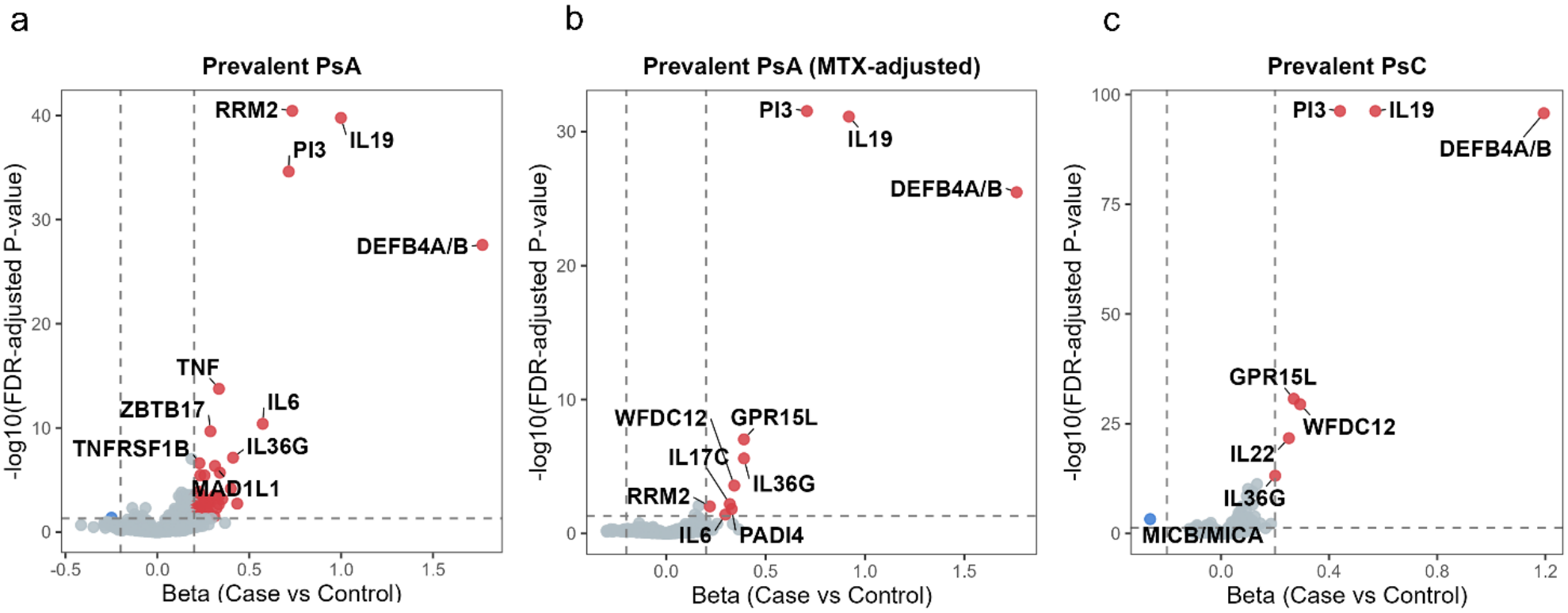
Differential plasma protein abundance in prevalent psoriatic disease. (a) Prevalent PsA (n = 115) versus controls (n = 42,487); (b) prevalent PsA versus controls after additional adjustment for methotrexate use; and (c) prevalent cutaneous-only psoriasis (PsC; n = 868) versus controls (n = 42,487). Controls were participants without prevalent psoriasis. Volcano plots show β coefficients against −log10(FDR-adjusted P values). Dashed lines indicate |β| = 0.2 and FDR-adjusted P = 0.05. Significant differential abundance was defined as FDR-adjusted *P* < 0.05 and |β| > 0.2. Red indicates elevated proteins, blue indicates reduced proteins, and grey indicates non-significant differences. Abbreviations: PsA, psoriatic arthritis; PsC, cutaneous-only psoriasis; FDR, false discovery rate; MTX, methotrexate.

After additional adjustment for methotrexate use, ten proteins remained significantly elevated in PsA (Figure 3b, Table S6). For prevalent PsC, seven proteins were elevated and one was reduced, six of which overlapped with PsA-related signals, indicating shared inflammatory protein signatures across psoriatic disease states (Figure 3c, Table S7).

IL36G was robustly elevated in both prevalent PsC and prevalent PsA, consistent with its role in active cutaneous inflammation and its ability to distinguish psoriatic from non-psoriatic skin disorders^15^. In contrast, IL6 was more prominently associated with incident and prevalent PsA, potentially reflecting its involvement in systemic and articular inflammation.

Pathway enrichment analyses further highlighted distinct patterns across disease states (Tables S8-S9). Proteins associated with incident PsA were enriched for antimicrobial defence, cytokine and chemokine receptor binding and the IL-17 signalling pathway. Prevalent PsA showed broad systemic inflammatory signatures, including inflammatory responses, leukocyte activation and leukocyte adhesion to vascular endothelium, whereas prevalent PsC, alongside Th17-related immune activation, showed epidermal signatures such as keratinocyte proliferation and serine protease activity.

### Clinical and genetic risk correlates of PsA

Baseline methotrexate use was strongly associated with subsequent PsA progression in the PsC subgroup (HR 8.4, 3.2-22.0). Genetic analyses showed that the psoriasis PRS remained independently associated with incident PsA after adjustment for clinical covariates, with consistent effects observed in both the general population (HR 1.3, 1.1-1.5) and PsC subgroup (HR 1.3, 1.007-1.6) (Table S10). In contrast, individual *HLA-B*27:05 and *HLA-C06:02* variants were not associated with incident PsA in either cohort.

### Proteomic, clinical and genetic predictive modelling

Elastic-net penalized Cox regression with nested cross-validation was used to derive multivariable prognostic signatures and evaluate model discrimination. In population-level predictive analyses (83 events among 42,899 participants with available PRS data), the PRS-based genetic model demonstrated modest discrimination (C-index 0.66, 95% CI 0.59-0.72). The ProRS demonstrated improved discrimination relative to the genetic model (C-index 0.75, 0.70-0.81; ΔC-index 0.09, 0.02-0.17). The clinical model attained a C-index of 0.82 (0.75-0.88). Integration of clinical and proteomic features further improved discrimination (C-index 0.86, 0.81-0.91), compared against the clinical model (ΔC-index 0.05, 0.01-0.08), and the genetic model (ΔC-index 0.20, 0.13-0.28). The 10-year time-dependent AUCs were 0.75, 0.80 and 0.85 for the ProRS, clinical and combined models, respectively (Figure 4). Participants in the highest ProRS quintile had a 10-year PsA risk of 0.58% (95% CI 0.41-0.76), compared with 0.11% (0.07-0.15) in the remaining quintiles (5-year risks in Table S11). Clinical model performance was largely driven by baseline PsC status, a major determinant of incident PsA risk in population-level analyses.

**Figure 4.**
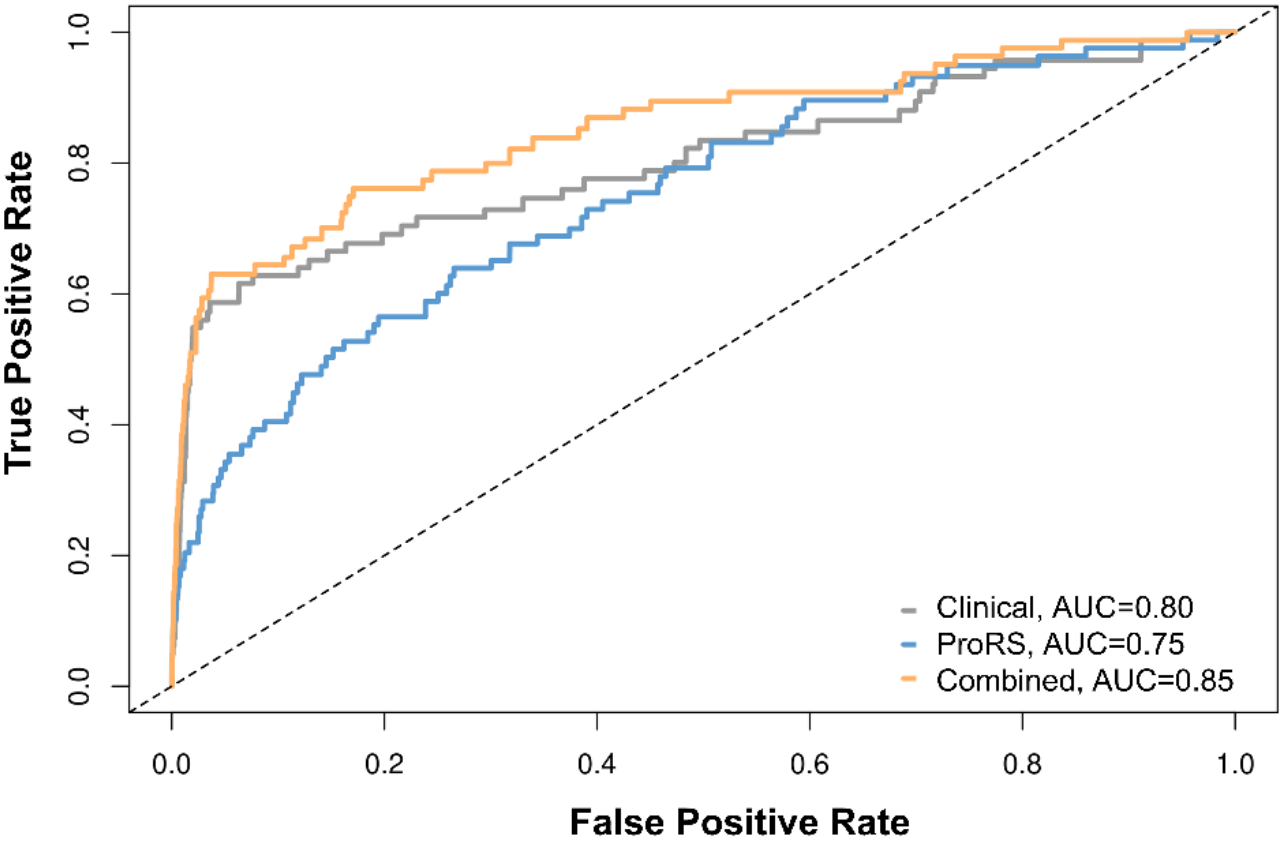
Ten-year time-dependent ROC curves for prediction of incident PsA. Ten-year time-dependent ROC curves for prediction of incident PsA (83 events among 42,899 participants). The x-axis represents the false positive rate (1 - specificity) and the y-axis represents the true positive rate (sensitivity). Curves correspond to the clinical model, the ProRS and the combined model. The diagonal dashed line indicates random prediction performance. Abbreviations: PsA, psoriatic arthritis; ROC, receiver operating characteristic.

Predictive analyses were repeated within the PsC subgroup (42 events among 863 participants) and were considered exploratory. The ProRS yielded a C-index of 0.65 (0.57-0.73), compared with 0.60 (0.51-0.69) for the clinical model, and combining the two gave a C-index of 0.67 (0.58-0.77). Protein selection was partly consistent across folds and analyses. The number of events, C-index and selected proteins for each outer fold are reported in Tables S12-S13.

### Calibration and sensitivity analyses

The combined model had a calibration slope of 0.91 in population-level analyses. Additional adjustment for covariates identified using the Prodente R package yielded consistent results in the cross-sectional analyses (Figure S1, Table S14). Sensitivity analyses excluding cases diagnosed within the first year of follow-up yielded broadly consistent results (Table S15). Sensitivity analyses without CRP adjustment yielded consistent findings (Table S16). For incident PsA and PsA progression, all proteins identified in the primary analyses remained significant at FDR-adjusted P < 0.05, and additional proteins also reached significance after removal of CRP adjustment.

## Discussion

In this large prospective plasma proteomic study, baseline circulating proteins were associated with incident PsA risk and improved risk discrimination. Associations were observed both in the overall population at risk and among individuals with established PsC, for whom targeted surveillance and prevention are particularly relevant. These findings suggest that a circulating proteomic profile associated with subsequent PsA diagnosis is not fully captured by established clinical or genetic risk factors, although validation in clinically characterised psoriasis cohorts is required before clinical application.

The PsC-to-PsA progression analysis is clinically important because this is the group in whom surveillance or prevention would be targeted. Despite limited events, several proteins associated with incident PsA in the overall population, including CCL20, IL19 and PI3, were also implicated in PsC-to-PsA progression. IL19, PI3 and DEFB4A/B appeared across multiple psoriatic disease analyses, consistent with a shared inflammatory axis involving keratinocyte activation, antimicrobial defence and IL-17-related inflammation^16–18^. We therefore regard them primarily as markers of psoriatic inflammation rather than PsA-specific signals, although their higher pre-diagnostic levels among individuals who later developed PsA may reflect a more pronounced or systemic inflammatory state before recorded clinical diagnosis.

Other signals may point to biology beyond shared cutaneous inflammation. CCL20 is part of the CCR6-CCL20 axis and has been implicated in immune-cell recruitment and IL-23-driven inflammation across skin, entheseal and synovial tissues^19^. SOD3, which has roles in extracellular redox regulation^20,21^, was identified only in the PsC-to-PsA progression analysis. IL6, which was more prominent in PsA than in PsC, may reflect systemic and articular inflammation and warrants further investigation in relation to musculoskeletal progression. These protein-level findings are hypothesis-generating, but they suggest that progression from PsC to PsA may involve systemic inflammatory and tissue-response pathways beyond cutaneous inflammation alone. Pathway analyses supported partial overlap between psoriasis and PsA inflammatory biology, with broader systemic immune activation in PsA, but these findings remain exploratory because plasma enrichment analyses do not establish tissue-specific or causal mechanisms.

The protein risk score showed stronger discrimination than the psoriasis PRS available in UK Biobank and added information to clinical predictors. This comparison does not establish superiority over PsA-directed genetic models, although a previously published PsA-directed genetic classifier performed poorly when externally validated in UK Biobank^22^.

Importantly, population-level prediction and prediction of progression among people with psoriasis address different questions. In the overall population, the strong performance of the clinical model was largely driven by baseline PsC status, a major determinant of incident PsA risk. However, identifying this high-risk group does not establish which individuals with psoriasis are most likely to develop PsA. Among people with established psoriasis, the setting most relevant to dermatology practice, discrimination remained modest across models, with slightly higher C-indices for the ProRS and combined models than for the clinical model. Given the limited number of incident events, these findings should be considered exploratory. The ProRS should therefore be regarded as an internally validated exploratory signature rather than a clinically deployable test. These findings support further development and validation of proteomic risk models in psoriasis cohorts with detailed clinical phenotyping, treatment data, musculoskeletal assessment, imaging and adjudicated PsA outcomes. If validated, a blood-based protein score could be used in dermatology clinics alongside screening questionnaires to prioritise patients with psoriasis for rheumatological assessment, and to enrich trials of PsA prevention.

Strengths of this study include its large-scale population-based design, prospective proteomic measurement before recorded PsA diagnosis, evaluation of both population-level PsA risk and PsC-to-PsA progression, comparison with clinical and genetic predictors, and use of incident psoriasis and prevalent psoriatic disease analyses to contextualise prospective PsA-associated proteins. This design allowed incident PsA signals to be interpreted against both general psoriasis biology and established disease signatures, while preserving the prospective analysis as the main basis for risk inference.

Several limitations should be considered. Psoriasis and PsA were defined using linked health records, which may under-ascertain mild or early disease. Diagnoses could not be independently validated against specialist assessments, and diagnostic misclassification remains possible. The recorded date of PsA diagnosis may lag behind symptom onset, so pre-diagnostic protein differences should not necessarily be interpreted as pre-symptomatic. Excluding cases diagnosed within the first year of follow-up reduces, but does not eliminate, the possibility that PsA was already present but unrecognised at baseline. The number of incident PsA events was limited, particularly among individuals with PsC, reducing precision and increasing the risk of model instability and overfitting despite nested cross-validation. Plasma proteins may not fully reflect biological processes in skin, enthesis, synovium or bone. Psoriasis severity, disease duration and treatment exposure were incompletely captured: baseline CRP, methotrexate use and time from first recorded psoriasis diagnosis served as proxies, but phototherapy, biologic therapy and specialist dermatology care are not reliably recorded in UK Biobank. Residual confounding by psoriasis severity and treatment therefore remains possible, particularly for proteins closely related to active skin inflammation. The cohort was predominantly middle-aged and of European ancestry, limiting generalisability. Finally, the prediction models require independent external validation in larger psoriasis cohorts before clinical use.

In conclusion, circulating proteins measured before recorded diagnosis were associated with incident PsA and improved risk discrimination. Prospective PsA-associated proteins partly overlapped with broader psoriasis-related inflammatory signatures, but also suggested additional biology related to systemic immune activation, tissue remodelling and oxidative stress among individuals who subsequently developed PsA. These findings support plasma proteomics as a promising approach for biologically informed PsA risk stratification and provide a foundation for validation studies in clinically characterised psoriasis cohorts.

## Author Contributions

WJC and SSZ contributed to conceptualization, data curation, formal analysis, investigation, methodology, original draft writing, and review and editing of the manuscript. JCW contributed to methodology. SSZ and ZRY acted as senior authors and contributed to visualization, validation, project administration, and supervision of the entire study. All authors interpreted the findings, revised the manuscript critically, and approved the final submitted version.

## Data Availability

Data from UK Biobank are available to bona fide researchers for health-related research in the public interest, subject to registration, application, and approval by UK Biobank. All other data generated or analysed during this study are included in this article and its supplementary materials.

## Ethics and Patient Consent

UK Biobank has ethical approval as a Research Tissue Bank (REC 11/NW/0382). All participants provided informed consent. This research was conducted under UK Biobank application 72723.

## Artificial Intelligence disclosure

Claude (Anthropic) was used to assist with language editing. No AI tools were used for data collection, analysis or interpretation. The authors reviewed all content and take full responsibility for the manuscript.

## References

1. Veale DJ, Fearon U. The pathogenesis of psoriatic arthritis. Lancet 2018; 391:2273–84.

2. Griffiths CEM, Armstrong AW, Gudjonsson JE, Barker J. Psoriasis. Lancet 2021; 397:1301–15.

3. Kharouf F, Gladman DD. Advances in the management of psoriatic arthritis in adults. BMJ 2024; 387:e081860.

4. Kishimoto M, Deshpande GA, Fukuoka K, et al. Clinical features of psoriatic arthritis. Best Pract Res Clin Rheumatol 2021; 35:101670.

5. Haroon M, Gallagher P, FitzGerald O. Diagnostic delay of more than 6 months contributes to poor radiographic and functional outcome in psoriatic arthritis. Ann Rheum Dis 2015; 74:1045–50.

6. Zabotti A, De Marco G, Gossec L, et al. EULAR points to consider for the definition of clinical and imaging features suspicious for progression from psoriasis to psoriatic arthritis. Ann Rheum Dis 2023; 82:1162–70.

7. Scher JU, Ogdie A, Merola JF, Ritchlin C. Preventing psoriatic arthritis: focusing on patients with psoriasis at increased risk of transition. Nat Rev Rheumatol 2019; 15:153–66.

8. Geyer PE, Holdt LM, Teupser D, Mann M. Revisiting biomarker discovery by plasma proteomics. Mol Syst Biol 2017; 13:942.

9. Sun BB, Chiou J, Traylor M, et al. Plasma proteomic associations with genetics and health in the UK Biobank. Nature 2023; 622:329–38.

10. Bycroft C, Freeman C, Petkova D, et al. The UK Biobank resource with deep phenotyping and genomic data. Nature 2018; 562:203–09.

11. Dilthey A, Leslie S, Moutsianas L, et al. Multi-population classical HLA type imputation. PLoS Comput Biol 2013; 9:e1002877.

12. Deborah J, Thompson DW, Saskia Selzam, Iliana Peneva, Rachel Moore, Kevin Sharp, William A. Tarran, Edward J. Beard, Fernando Riveros-Mckay, Carla Giner-Delgado, Duncan Palmer, Priyanka Seth, James Harrison, Marta Futema, Genomics England Research Consortium, Gil McVean, Vincent Plagnol, Peter Donnelly, Michael E. Weale. UK Biobank release and systematic evaluation of optimised polygenic risk scores for 53 diseases and quantitative traits. medRxiv 2022.

13. Thompson DJ, Wells D, Selzam S, et al. A systematic evaluation of the performance and properties of the UK Biobank Polygenic Risk Score (PRS) Release. PLoS One 2024; 19:e0307270.

14. Pietzner M, Beuchel C, Demircan K, et al. Machine learning-guided deconvolution of plasma protein levels. Mol Syst Biol 2025; 21:1822–44.

15. Cohen JN, Bowman S, Laszik ZG, North JP. Clinicopathologic overlap of psoriasis, eczema, and psoriasiform dermatoses: A retrospective study of T helper type 2 and 17 subsets, interleukin 36, and β-defensin 2 in spongiotic psoriasiform dermatitis, sebopsoriasis, and tumor necrosis factor α inhibitor-associated dermatitis. J Am Acad Dermatol 2020; 82:430–39.

16. Gallagher G. Interleukin-19: multiple roles in immune regulation and disease. Cytokine Growth Factor Rev 2010; 21:345–52.

17. Xiao M, Zhang W, Liu W, et al. Osteocytes regulate neutrophil development through IL-19: a potent cytokine for neutropenia treatment. Blood 2021; 137:3533–47.

18. Taylor TC, Coleman BM, Arunkumar SP, et al. IκBζ is an essential mediator of immunity to oropharyngeal candidiasis. Cell Host Microbe 2023; 31:1700–13.e4.

19. Shi Z, Garcia-Melchor E, Wu X, et al. Targeting the CCR6/CCL20 Axis in Entheseal and Cutaneous Inflammation. Arthritis Rheumatol 2021; 73:2271–81.

20. Wang S, Nikamo P, Laasonen L, et al. Rare coding variants in NOX4 link high ROS levels to psoriatic arthritis mutilans. EMBO Mol Med 2024; 16:596–615.

21. Wu Y, Hou M, Deng Y, et al. Swimming exercise induces redox-lipid crosstalk to ameliorate osteoarthritis progression. Redox Biol 2025; 81:103535.

22. Soomro M, Stadler M, Dand N, et al. Comparative Genetic Analysis of Psoriatic Arthritis and Psoriasis for the Discovery of Genetic Risk Factors and Risk Prediction Modeling. Arthritis Rheumatol 2022; 74:1535–43.

