## Supplementary material for "Plasma proteomic signatures and prediction of incident psoriatic arthritis": Figure S1

### Figure S1. Evaluation of technical and biological confounding factors for proteomic associations with prevalent psoriatic disease

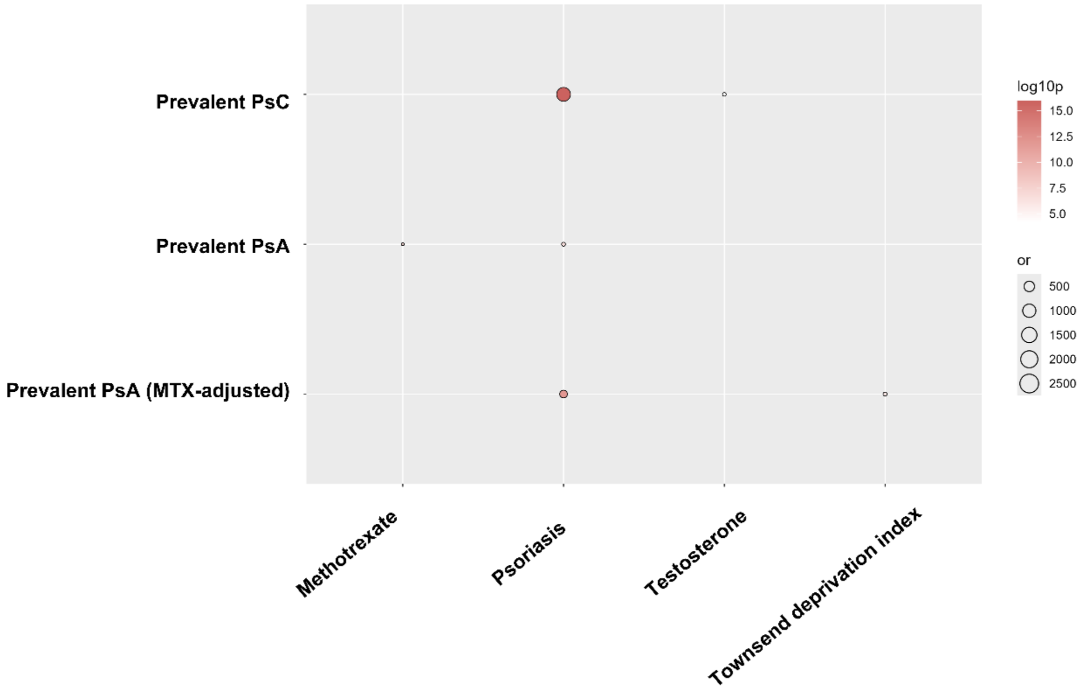


Enrichment of UK Biobank participant characteristics that explain variation in plasma protein levels, including technical, lifestyle, environmental and clinical factors, was tested among the full set of proteins associated with prevalent PsC and with prevalent PsA, including PsA after additional adjustment for MTX, using the Prodente R package. Enrichment was assessed using Fisher's exact test against a background of the 2,537 proteins measured in this study. Dot size represents the enrichment odds ratio and colour represents $-log10(P)$. Black outlines indicate significant enrichment after Bonferroni correction. Results after additional adjustment for the factors identified for each protein are shown in Table S14. Abbreviations: MTX, methotrexate; PsA, psoriatic arthritis; PsC, cutaneous-only psoriasis.
